# Simulated software updates that change audio processing can mimic cognitive change in speech-based measures for Alzheimer’s disease trials: stability and recalibration across three speech datasets

**DOI:** 10.64898/2026.12.02.26369480

**Authors:** Adrián Ortiz, Aggelos Ioannidis, Lisa Chiang

**Author notes:** Corresponding author: Lisa Chiang, Cephalgo SAS, 8 rue des Veaux, 67000 Strasbourg, France.

## Abstract

**Background:** Speech recorded on participants’ phones, tablets and computers passes through audio processing that software updates change. Mid-trial, such changes can mimic cognitive decline or improvement.

**Methods:** Analytical validation (V3 framework) in three published datasets: English and Slovak picture description (78 Alzheimer’s disease [AD] vs 78 controls; 44 AD or mild cognitive impairment [MCI] vs 44 controls) and Spanish read speech (74 AD vs 87 MCI). The same audio, with added noise, was re-processed by three noise-reduction methods as simulated software versions (launch v1; updates v2, v3). Cephalgo’s Multi-stream model and a handcrafted-feature model were trained on one version and tested on a later one. We simulated 52-week trials with known decline in 17 timing features.

**Results:** For AD versus MCI, a simulated update changed the predicted group for 32% of people with handcrafted features and 27% (v2) or 21% (v3) with Multi-stream (difference at v3 -11.4 points, 95% CI -15.3 to -7.4). With fold-tuned settings, worst-case sensitivity and specificity were 17 and 19 points higher with Multi-stream (95% CI 11 to 23 and 13 to 24; 10 and 21 with fixed settings), and per-person ICC across versions was 0.66 vs 0.44. In simulated trials, one update made individual timing features decline at 12% to 164% of the true decline; Cephalgo’s recalibration removed 95% to 97% of the false trend.

**Conclusions:** In simulation, processing updates created false change in speech measures. With Multi-stream, per-person ICC across processing versions was 0.86 in the Slovak (development) and 0.66 in the Spanish dataset (handcrafted 0.67 and 0.44; paired 95% CIs exclude 0) and 0.79 in the English dataset (handcrafted 0.78), where worst-case AUC was 0.79 (handcrafted 0.75); recalibration kept simulated trends close to the true decline.

## 1. Introduction

Speech and language are affected in Alzheimer’s disease (AD), and automatic analysis of short recorded speech tasks has been studied widely as a way to detect and monitor cognitive impairment [2–4]. For use in clinical trials, a speech-based measure has to meet the same evaluation standards as other digital measures: verification of the recording, analytical validation of the computed measure, and clinical validation against outcomes [5, 6]. For speech, this covers the effect of hardware and recording conditions on the recordings and the reliability of the computed measures [5]; whether a measure’s output stays stable under realistic variation of its input is part of analytical validation [7].

Recording conditions in trials are not fixed. When participants record at home on their own phones, tablets or computers, each recording passes through audio processing that the operating system, the recording app or the web browser applies before any analysis: noise reduction, gain control and filtering. This processing is part of the device software and changes when the software is updated. An iPhone kept up to date received fifteen iOS updates in the twelve months to August 2026, from iOS 18.6.2 (20 August 2025) to iOS 26.6.1 (17 August 2026) [8]. In checks we reported earlier, a minor iOS release changed the processing applied even in the iPhone’s measurement mode [1]. Measurement mode is the iOS recording mode that Apple documents as intended to "minimize the amount of system-supplied signal processing", recording from the primary microphone [9], so a change there reaches recordings that were set up to avoid processing.

Recording hardware and processing are known to affect acoustic measures. Smartphone recordings show systematic and random differences from studio recordings in voice measures such as cepstral peak prominence, jitter and shimmer [10]; room acoustics and microphones change commonly used voice parameters [11]; different recording chains, including smartphones, differ in measured values while remaining highly correlated with a reference system [12]; and common compression formats change some acoustic features, with mel-frequency cepstral coefficients less stable than voice features [13]. For AD detection specifically, speech enhancement of benchmark recordings improved in-domain performance while reducing cross-domain robustness, and matched enhancement between training and test data reduced but did not remove the loss [14]. Outside speech, some software upgrades of a consumer wearable were associated with changes in measured daily activity, while hardware upgrades were not [15].

For longitudinal trials, a change of processing during follow-up raises a different problem from a fixed difference between devices. In a longitudinal trial the same participant is recorded before and after the update, so a step in the recordings can be read as decline or improvement and can hide or mimic a treatment effect (Figure 1). The United States Food and Drug Administration (FDA) guidance on digital health technologies asks sponsors to keep a record of the timing and nature of updates for each technology, to ensure that measurements remain fit for purpose after an operating-system update, to compare data from before and after an update when measurements change, and to specify before unblinding how such differences will be addressed in the analysis [16].

**Figure 1.**
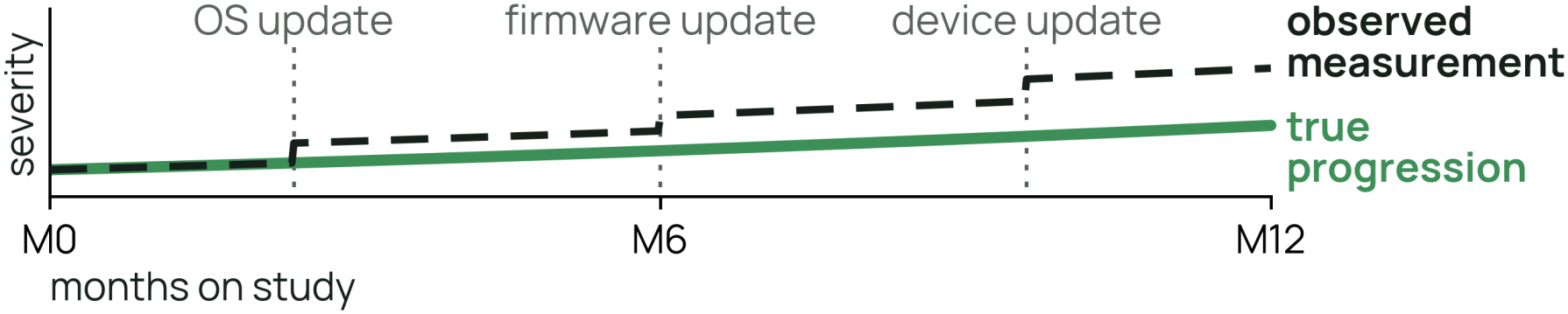
A device update changes the recording, which can look like clinical change. Schematic: true progression (green) and observed measurement (dashed) over 12 months on study; each operating-system, firmware or device update adds a step to the observed measurement.

Our earlier work showed, in Parkinson’s disease speech, that the choice of noise-reduction method explained 2% of the variance in the Multi-stream model’s output, against 22% for a handcrafted-feature model [7], and that the Multi-stream pipeline kept sensitivity between 86.4% and 97.7% across six simulated update scenarios while three benchmark models (HuBERT, Wav2Vec2 and a gradient-boosted classifier on handcrafted acoustic features) fell as low as 51% to 56% [17]. Here we extend this analytical validation to AD and mild cognitive impairment (MCI) and to the longitudinal setting. We asked three questions: (1) how often does a simulated audio processing update change the predicted group of the same person; (2) how stable across processing versions are the predictions of Cephalgo’s Multi-stream model and of a model built on handcrafted speech features; and (3) in simulated 52-week trials with a known decline, how large is the false trend that one update adds to speech timing features, and how much of it does Cephalgo’s recalibration remove?

The Multi-stream model is studied here for adults with AD or MCI who record a short speech task in a clinical trial; the users of its output are trial sponsors and their analysts, and the recordings can come from completed trials, clinic visits or home sessions. The three datasets cover English, Slovak and Spanish speakers aged 50 or over, and people differ in the devices they record on and in how soon they install updates (Section 2.9), so a processing change can reach some participants earlier than others.

## 2. Methods

### 2.1 Study design and reporting

This is an analytical validation study within the DiMe V3 framework [6] that uses three published speech datasets and simulated changes of audio processing. All performance measures were computed on speakers not used for training. Reporting follows the TRIPOD+AI statement where it applies [18]; the completed checklist is Supplementary File S4. The Multi-stream configuration was fixed on Dataset 2 before it was run on Dataset 1 and Dataset 3. Dataset 2 results are therefore development results. Dataset 1 and Supplementary Table S5 (Dataset 3 with the same fixed settings) are evaluations of the frozen configuration. The main Dataset 3 results use settings tuned within training folds, for both models in the same way (Section 2.6); results with the fixed settings are reported in full in Supplementary Table S5. In TRIPOD+AI terms, the study evaluates classifiers that predict AD (versus controls in Datasets 1 and 2, versus MCI in Dataset 3) from recorded speech under simulated changes of audio processing, and develops the Multi-stream configuration in Dataset 2; "speech-based measures" in the title covers these classifier outputs and the speech timing features of Section 2.9. Analysis plans were written as dated files before the outcomes they cover were computed: the plan fixing the Multi-stream configuration on 15 October 2026 (18:33 CEST), with the configuration frozen on Dataset 2 at 18:43 CEST the same day, before it was run on Dataset 1; the recalibration simulation plan on 16 October 2026 (06:18 CEST); and the AD versus MCI plan for Dataset 3 on 16 October 2026 (09:24 CEST). The plans, with their dated amendments, are available from the corresponding author on request; the study was not registered in a public registry.

### 2.2 Datasets

Three published datasets were used (Table 1). All audio was converted to mono at 16 kHz before any model.

**Table 1.** Datasets.

|  | **Dataset 1** | **Dataset 2** | **Dataset 3** |
|---|---|---|---|
| Source | ADReSS [19] (DementiaBank Pitt [20]) | EWA-DB [21] | Ivanova et al. [22] |
| Language and task | English, Cookie Theft picture description | Slovak, kitchen picture description | Spanish, reading two sen-tences of Don Quixote |
| Groups (n) | AD 78, controls 78 | AD or MCI 44 (41 AD, 3 MCI), controls 44 | AD 74, MCI 87 |
| Selection | All speakers, challenge train and test combined | All AD or MCI speakers with published audio; controls matched 1:1 by sex and nearest age | All speakers |
| Age, years, mean (SD) | 50 to 79 (range); groups matched by age band and sex by design [19] | 80.4 (7.7) vs 80.3 (7.5) | 79.5 (7.9) vs 79.4 (9.7) |
| Women | 55% vs 55% (43 of 78 each) [19] | 61% vs 61% | 59% vs 72% |
| Cognitive scale | MMSE mean 17.8 (5.5) vs 29.0 (1.2)<sup>a</sup> | MoCA mean 14.7 vs 24.1 | Not available |
| Recording length | Median 76.7 s (AD), 60.3 s (controls) | Mean 80.8 s | Median 53 s (AD), 46 s (MCI) |
| Notes | Released audio already noise-reduced | Low-quality flag in source: 25% vs 36% (kept) | Stereo files 47% vs 68% (downmixed) |
| Held out for trial simulation | 78 | 45 | Not used |

<sup>a</sup> Pooled from the ADReSS training and test set tables [19] (training: 17.0 (5.5) vs 29.1 (1.0), n = 54 per group; test: 19.5 (5.3) vs 28.8 (1.5), n = 24 per group).

#### Dataset 1 (English picture description)

The ADReSS challenge dataset [19], drawn from the DementiaBank Pitt corpus [20]: Cookie Theft picture descriptions by 78 people with AD and 78 controls. The challenge training and test sets were combined and all 156 speakers were used in cross-validation; the challenge split was not used. The released audio is already noise-reduced by the dataset providers, so the "original" condition of this dataset is itself a processed signal. Median recording length was 76.7 s for AD and 60.3 s for controls.

#### Dataset 2 (Slovak picture description)

The EWA-DB database [21]: one picture-description recording per speaker (kitchen scene; mean length 80.8 s). All 44 speakers in the AD or MCI group with published audio were used (41 AD, 3 MCI). Controls were matched 1:1 by sex and nearest age, without replacement, from the 860 controls with a picture description of at least 10 s, giving 44 controls. Group labels are the source diagnosis labels; controls were not uniformly screened by the source criteria (control MoCA range 15 to 30). Recordings flagged as low quality in the source were kept.

#### Dataset 3 (Spanish read speech)

The Spanish reading corpus of Ivanova et al. [22]: reading aloud of the opening two sentences of Don Quixote by 74 people with AD and 87 with MCI, all included. No clinical metadata file was available; group, sex and age were taken from the file names. Stereo files made up 47% of AD and 68% of MCI recordings; all files were downmixed to mono. This dataset gives the hardest comparison, AD versus MCI.

#### Collection period and setting, as reported by each source

Dataset 1: the Pitt cohort enrolled participants from March 1983 to March 1988 in the research programme of one behavioural neurology clinic [20]; the ADReSS paper gives no separate collection dates [19]. Dataset 2: recordings were made on a mobile application at several recording sites across Slovakia, by trained administrators; AD and MCI participants were recruited mainly from one memory centre [21]; the speaker table of the database dates the recordings from 26 February 2021 to 24 March 2023 [21]. Dataset 3: reading aloud in a soundproof room at the University of Salamanca, Spain, with the same microphone for all participants; the paper says participants were assessed "in the past years", and neither the paper nor the DementiaBank corpus record gives dates [22, 32].

### 2.3 Simulated audio processing versions

Real before-and-after pairs of the same recording cannot be produced on one device, because a past software version cannot be re-run and replaying recordings through a loudspeaker adds a new acoustic path to every take [7]. We therefore held the source audio fixed and changed only the processing step. Each recording received one level of additive noise, drawn at random per recording within a fixed range, and the same noisy signal was then processed by three different noise-reduction methods, each standing for one software version:

- **v1 (launch):** a classical noise-reduction method;
- **v2 (first update):** a second classical method that estimates and removes noise differently from v1;
- **v3 (second update):** a third classical method that differs from both.

Three post-update scenarios were evaluated: **A**, trained on v1 and tested on v2; **B**, trained on v1 and tested on v3; **C**, trained on v1 and v2 and tested on v3. Performance on the original audio as released (not re-processed), trained and tested on the original audio, is reported as the reference. A fourth classical noise-reduction method (v4) was run as a stress test for the simulated trials (Section 2.9) and their recalibration (Section 3.5) and is reported in Supplementary Table S3.

### 2.4 Input quality

Every processed version of every recording was analysed separately. No recording was rejected for poor input: recordings flagged as low quality in the source (Dataset 2) were analysed as they were.

### 2.5 Models

#### Cephalgo Multi-stream model

The Multi-stream model returns one prediction per recording. It was built to stay stable across recording conditions. Its composition, inputs and settings are proprietary (Code and model availability); the same configuration was used in all three datasets, with settings as described in Section 2.6.

#### Comparator: handcrafted-feature model

An XGBoost classifier on standard handcrafted speech features from the published AD speech literature [3, 4].

### 2.6 Training and evaluation

Both models were evaluated with speaker-level stratified 5-fold cross-validation repeated 10 times; no speaker was in training and test together. In each scenario the models were trained on the training version(s) and tested on the held-out speakers’ later version. Both models were evaluated in the same way, on the same folds, and no test speaker or test version was used in any choice. Datasets 1 and 2 used fixed settings; Dataset 3 is reported with settings tuned within training folds and with the fixed settings (Supplementary Table S5). No sample-size calculation was done. All speakers of the compared groups in each dataset were used, apart from the Dataset 2 controls, which were matched 1:1 to its 44 AD or MCI speakers (Section 2.2).

### 2.7 Outcome measures

AD was the positive class in every dataset. The outcome is the group label of each source dataset: the clinical consensus diagnosis of the Pitt cohort [20], the diagnosis by a psychiatrist or neurologist recorded before recruitment in EWA-DB [21], and the group from the neuropsychological and cognitive evaluation of the Dataset 3 corpus [22]. The assessors who set these labels were not involved in this study, and their qualifications are those given in the source papers; the authors did not assess or relabel any participant. The source papers do not state whether the assessors were blind to the speech recordings, and the labels were fixed before this study began. For each scenario we report accuracy, area under the receiver operating characteristic curve (AUC), sensitivity (AD identified as AD) and specificity (controls, or MCI in Dataset 3, identified as such), averaged over repeats. The **worst case** is the lowest value of each measure over scenarios A, B and C, taken for each measure separately, so the worst-case values of one model can come from different scenarios.

#### Changed classification

With the model trained on v1, the share of speakers whose predicted group differed between their v1 recording and their v2 (or v3) recording, averaged over repeats. The person’s condition is the same in both recordings, so every change is caused by the processing.

#### Reproducibility

The intraclass correlation coefficient ICC(A,1) (two-way, absolute agreement, single measure [29]) of each model’s predicted probability for the same speaker across v1, v2 and v3, with the model trained on v1, averaged over repeats.

### 2.8 Statistical analysis

Confidence intervals (95%) came from a speaker-level bootstrap of out-of-fold predictions (1,000 resamples; models not refitted), with the same resamples for both models so that differences are paired. In each resample, speakers were drawn with replacement, each measure was computed on every repeat’s out-of-fold predictions for the drawn speakers and averaged over the 10 repeats, and worst-case values were taken over scenarios within the resample. Intervals for single models are percentile intervals; intervals for paired differences are basic intervals throughout. Intervals are not adjusted for multiple comparisons. A difference is described as such only when its paired 95% basic interval excludes 0 (marked * in figures and tables). No analysis by subgroup was run, and no method to equalise performance across groups was applied. Age and sex are the subgroup data the datasets provide: Dataset 1 gives age band and sex, Dataset 2 age and sex, and Dataset 3 age and sex taken from file names. Age and sex were matched by design in Datasets 1 and 2; in Dataset 3 they were not adjusted, and the share of women (59% vs 72%) and of stereo files (47% vs 68%) differed between the groups. Performance is reported per dataset and group only. None of the files used records race or ethnicity; Dataset 2 records years of education, which were not used.

### 2.9 Simulated 52-week trials

To test whether a processing update creates a false trend over time, we simulated trials using the held-out half of each of Datasets 1 and 2 (speakers split by a seeded split stratified by source diagnosis, AD, MCI or control, with half of each stratum, rounded down, kept for development: 78 of 156 and 45 of 88 held out). A development half was kept aside and no reported result uses it.

#### Measures

Seventeen speech timing features derived from published AD and MCI studies: speech tempo, articulation rate, phonation time (%), number of silent pauses, total and mean silent pause duration, hesitation ratio, pause rate, short (0.3 to 0.5 s), medium (0.5 to 2 s) and long (over 2 s) pauses per minute, long-pause share, speech segments per minute, mean speech-segment duration, response latency, utterance duration and the normalised pairwise variability index of syllabic intervals [23–28, 30].

#### Repeated sessions

Each recording was split at its midpoint into two halves, which stand in for two recordings of the same person on different days; each simulated session drew one half at random. Trends are expressed in units of the smallest detectable difference (SDD) per year, with SDD = 1.96 × SD(A − B) computed from the two halves of the v1 recording of all speakers in the dataset.

#### Trial design

Each trial lasted 52 weeks with 27 fortnightly sessions; enrolment was spread uniformly over 18 months; two software releases fell within the simulated enrolment and follow-up period and both carried the same update version, so each participant’s processing changed at most once, at the first release installed; for each participant’s device each release was installed after a rollout delay (uniform 0 to 120 days) plus an installation delay (log-normal, median 41.4 days, σ 1.30), with adoption probability 0.845. Sessions before the update used v1 processing and sessions after it used the update version (v2 or v3, each studied as a separate set). Over the simulated trials, 71% of participants received the update. Each trial resampled the held-out speakers with replacement and enrolled as many participants as there were held-out speakers (78 in Dataset 1, 45 in Dataset 2), so a speaker could enter a trial more than once; 100 trials were run per scenario.

#### Scenarios

Scenario 1: no true change. Scenario 2: a known decline was added to each participant, with a rate drawn from a normal distribution (mean -0.30, SD 0.15 SDD per year) and a linear, accelerating or decelerating shape; the true value is the mean per-participant straight-line slope (about -0.28 SDD per year). Because the false trend from an update is fixed in SDD per year, its size relative to the true decline scales inversely with the chosen rate.

#### Trend estimate

For each feature and trial, the trend was the mean of per-participant least-squares slopes (a two-stage estimate of a random-slope model), tested against 0 with a one-sample t-test. In a check on three trials per dataset and update (816 paired fits), the two-stage and linear mixed-model estimates correlated at r = 0.982 (median absolute difference 0.003 SDD per year); in Scenario 1 the mean absolute false trend over these three trials after recalibration was 0.016 SDD per year with the two-stage estimate and 0.013 with the mixed model (0.120 and 0.120 before); these values rest on three trials instead of the 100 behind Table 4 and vary more from trial to trial.

#### Recalibration and outcomes

Each simulated trial was analysed with and without Cephalgo’s recalibration (proprietary; Code and model availability), with the same trend estimate. Outcomes were, for Scenario 1, the mean absolute false trend over the 17 features, the share of the false trend removed and the share of feature-trial tests with p < 0.05; and for Scenario 2, the mean estimated trend against the true value, the share of the artificial change removed, the number of features whose estimate moved closer to the true value, and each feature’s measured decline as a percentage of the true decline. Confidence intervals came from a bootstrap over the 100 trials (2,000 resamples).

## 3. Results

### 3.1 Cohorts

Table 1 summarises the three datasets. In Dataset 1, groups were matched by age band and sex by the dataset providers (55% women in both groups; MMSE mean 17.8 vs 29.0). In Dataset 2, age and sex were balanced by design (mean age 80.4 vs 80.3 years; 61% women in both groups). In Dataset 3, mean age was similar (79.5 vs 79.4 years), the share of women differed (59% vs 72%) and so did the share of stereo files (47% vs 68%). Dataset 2, in which the configuration was chosen, shares its task type (picture description) with Dataset 1 and its age range (mean age about 80) with Dataset 3, and differs from both in language. Dataset 3 differs from both in task (reading aloud) and in comparison (AD versus MCI, not AD versus controls).

### 3.2 A simulated update changed the predicted group of the same people

In AD versus MCI (Dataset 3), with the model trained at launch, one update changed the predicted group for 32% of people with the handcrafted-feature model (32.2% at v2, 32.4% at v3) and for 27% with Multi-stream (27.1% at v2, 21.0% at v3), although each person’s recording differed only in its processing (Table 3). The paired differences were -5.0 percentage points (95% CI -8.9 to -1.2) at v2 and -11.4 percentage points (-15.3 to -7.4) at v3. With the fixed settings of Datasets 1 and 2 (Supplementary Table S5), the predicted group changed for 32.5% (handcrafted) and 28.4% (Multi-stream) of people at v2 (difference -4.0 percentage points, 95% CI -8.0 to 0.2) and for 31.0% and 23.5% at v3 (-7.5, -12.6 to -2.7).

**Table 2.** Performance on original audio and worst case after a simulated update. Worst case is, for each measure separately, the lowest value over scenarios A, B and C; the four worst-case values in a row can come from different scenarios. Differences are Multi-stream minus handcrafted with paired 95% CIs (basic intervals); * CI excludes 0. AUC differences in AUC units; other differences in percentage points. Dataset 3: settings tuned within training folds (Section 2.6); fixed settings in Supplementary Table S5. Differences are computed from unrounded values.

| **Dataset** | **Model** | **Original audio, accuracy** | **Original audio, AUC** | **Original audio, sensitivity** | **Original audio, specificity** | **Worst case, accuracy** | **Worst case, AUC** | **Worst case, sensitivi-ty** | **Worst case, specifici-ty** |
|---|---|---|---|---|---|---|---|---|---|
| 1 (AD vs controls) | Multi-stream | 74.4% | 0.840 | 75.6% | 73.1% | 71.2% | 0.792 | 58.6% | 69.1% |
| 1 | Handcrafted | 72.1% | 0.805 | 73.7% | 70.5% | 67.5% | 0.747 | 57.9% | 69.9% |
| 1 | Difference | +2.2 (-1.1 to 5.8) | +0.035 (0.007 to 0.063)* | +1.9 (-2.7 to 6.4) | +2.6 (-2.3 to 7.7) | +3.7 (0.6 to 8.5)* | +0.045 (0.015 to 0.085)* | +0.6 (-5.8 to 7.2) | -0.8 (-6.1 to 3.1) |
| 2 (AD or MCI vs controls) | Multi-stream | 78.3% | 0.814 | 77.7% | 78.9% | 66.7% | 0.714 | 59.5% | 72.7% |
| 2 | Handcrafted | 71.3% | 0.783 | 71.8% | 70.7% | 61.9% | 0.677 | 53.4% | 68.2% |
| 2 | Difference | +7.0 (1.6 to 11.8)* | +0.031 (-0.022 to 0.083) | +5.9 (-0.9 to 11.5) | +8.2 (-0.6 to 15.5) | +4.8 (-1.9 to 11.5) | +0.037 (-0.036 to 0.099) | +6.1 (-5.5 to 14.5) | +4.5 (-2.4 to 12.6) |
| 3 (AD vs MCI) | Multi-stream | 66.4% | 0.722 | 68.0% | 65.1% | 61.9% | 0.680 | 45.1% | 58.2% |
| 3 | Handcrafted | 62.2% | 0.662 | 62.3% | 62.2% | 56.5% | 0.627 | 28.5% | 39.7% |
| 3 | Difference | +4.2 (-0.1 to 8.6) | +0.060 (0.005 to 0.114)* | +5.7 (-0.6 to 11.9) | +2.9 (-2.9 to 8.2) | +5.4 (0.3 to 9.6)* | +0.053 (-0.003 to 0.103) | +16.6 (10.8 to 22.6)* | +18.5 (13.2 to 24.0)* |

**Table 3.** Changed classifications and reproducibility after a simulated update. Changed classification: share of speakers whose predicted group differed between their v1 and later recording, model trained on v1. ICC(A,1) of predicted probability across v1, v2 and v3, model trained on v1. 95% CIs in brackets (percentile intervals for single models, basic intervals for differences); * paired CI excludes 0. Dataset 3: settings tuned within training folds; fixed settings in Supplementary Table S5. Differences are computed from unrounded values.

| **Dataset** | **Model** | **Changed at v2** | **Changed at v3** | **ICC(A,1) across v1 to v3** |
|---|---|---|---|---|
| 1 | Multi-stream | 16.0% [12.4, 19.5] | 22.1% [17.5, 27.0] | 0.792 [0.749, 0.827] |
| 1 | Handcrafted | 19.1% [15.6, 23.0] | 22.5% [18.6, 26.5] | 0.777 [0.731, 0.818] |
| 1 | Difference (points) | -3.1 [-6.9, 0.6] | -0.4 [-4.6, 3.8] | +0.015 [-0.017, 0.045] |
| 2 | Multi-stream | 14.1% [9.3, 19.1] | 18.2% [12.5, 23.9] | 0.858 [0.809, 0.896] |
| 2 | Handcrafted | 25.1% [19.3, 30.7] | 25.9% [20.5, 31.1] | 0.672 [0.582, 0.748] |
| 2 | Difference (points) | -11.0 [-16.4, -6.1]* | -7.7 [-13.1, -1.7]* | +0.186 [0.122, 0.242]* |
| 3 | Multi-stream | 27.1% [24.2, 30.2] | 21.0% [18.1, 23.9] | 0.657 [0.611, 0.699] |
| 3 | Handcrafted | 32.2% [28.0, 36.5] | 32.4% [28.5, 36.6] | 0.437 [0.379, 0.488] |
| 3 | Difference (points) | -5.0 [-8.9, -1.2]* | -11.4 [-15.3, -7.4]* | +0.220 [0.178, 0.266]* |

**Table 4.** False trends in simulated 52-week trials and recalibration. 17 timing features; 100 trials per cell; units: SDD per year (SDD = 1.96 × SD of the difference between the two halves of the v1 recording; Section 2.9); 95% CIs from 2,000 bootstrap resamples over trials.

| **Dataset (held out)** | **Update** | **Scenario 1, no true change: mean absolute false trend, before → after** | **Share re-moved (95% CI)** | **Tests with p < 0.05, be-fore → after** | **Scenario 2, true trend -0.28: mean estimated trend, before → after** | **Share of artifi-cial change re-moved (95% CI)** | **Features closer to true** |
|---|---|---|---|---|---|---|---|
| 1 (78) | v2 | 0.080 → 0.003 | 96.1% (92.9 to 97.0) | 61.2% → 1.5% | -0.315 → -0.285 | 97.1% (93.5 to 97.9) | 17 of 17 |
| 1 (78) | v3 | 0.067 → 0.003 | 94.9% (91.0 to 95.7) | 54.9% → 2.4% | -0.312 → -0.286 | 95.3% (91.0 to 96.3) | 16 of 17 |
| 2 (45) | v2 | 0.118 → 0.004 | 97.0% (94.4 to 98.1) | 54.3% → 1.4% | -0.321 → -0.283 | 97.3% (95.0 to 98.2) | 16 of 17 |
| 2 (45) | v3 | 0.104 → 0.005 | 95.2% (92.3 to 97.2) | 52.9% → 1.5% | -0.319 → -0.285 | 95.7% (93.1 to 97.2) | 17 of 17 |
| 1 (78) | None (control) | n/a | n/a | n/a | -0.284 → -0.284 (95% CI -0.287 to -0.281) | n/a | n/a |
| 2 (45) | None (control) | n/a | n/a | n/a | -0.283 → -0.283 (95% CI -0.288 to -0.278) | n/a | n/a |

True mean trend in Scenario 2: -0.284 (Dataset 1) and -0.283 (Dataset 2) SDD per year.

Against controls, the worse of v2 and v3 changed the predicted group for 23% (handcrafted) and 22% (Multi-stream) of people in Dataset 1, and for 26% and 18% in Dataset 2 (Table 3). In Dataset 2 the paired differences were -11.0 percentage points (95% CI -16.4 to -6.1) at v2 and -7.7 percentage points (-13.1 to -1.7) at v3; in Dataset 1 both CIs included 0.

### 3.3 Performance on original audio and after updates

On original audio, Multi-stream and the handcrafted-feature model reached AUC 0.84 vs 0.81 in Dataset 1, 0.81 vs 0.78 in Dataset 2 and 0.72 vs 0.66 in Dataset 3, with accuracy 74% vs 72%, 78% vs 71% and 66% vs 62% (Table 2; per-scenario values in Supplementary Table S1). In Dataset 3 the AUC difference on original audio was +0.060 (95% CI 0.005 to 0.114) with settings tuned within training folds and +0.011 (-0.053 to 0.067) with the fixed settings of Datasets 1 and 2 (Supplementary Table S5); in Dataset 1 it was +0.035 (0.007 to 0.063). In Dataset 2 the accuracy difference was +7.0 percentage points (1.6 to 11.8); the other original-audio differences in Datasets 1 and 2 had CIs that included 0 (Table 2).

In the worst case for each measure in AD versus MCI (Figure 2), Multi-stream was higher on accuracy (61.9% vs 56.5%; +5.4 percentage points, 95% CI 0.3 to 9.6), sensitivity (45.1% vs 28.5%; +16.6, 10.8 to 22.6) and specificity (58.2% vs 39.7%; +18.5, 13.2 to 24.0); worst-case AUC was 0.680 vs 0.627 (+0.053, -0.003 to 0.103). The handcrafted-feature model’s worst sensitivity occurred after the update to v2 and its worst specificity after the update to v3: the same model called most people with AD "MCI" after one update and most people with MCI "AD" after the other (Supplementary Table S1). With the fixed settings (Supplementary Table S5), Multi-stream was also higher in the worst case on accuracy (61.8% vs 56.1%; +5.7 percentage points, 95% CI 0.6 to 11.1), sensitivity (38.8% vs 28.6%; +10.1, 3.1 to 16.7) and specificity (62.2% vs 41.3%; +20.9, 13.7 to 27.8); worst-case AUC was 0.654 vs 0.629 (+0.025, -0.036 to 0.085).

**Figure 2.**
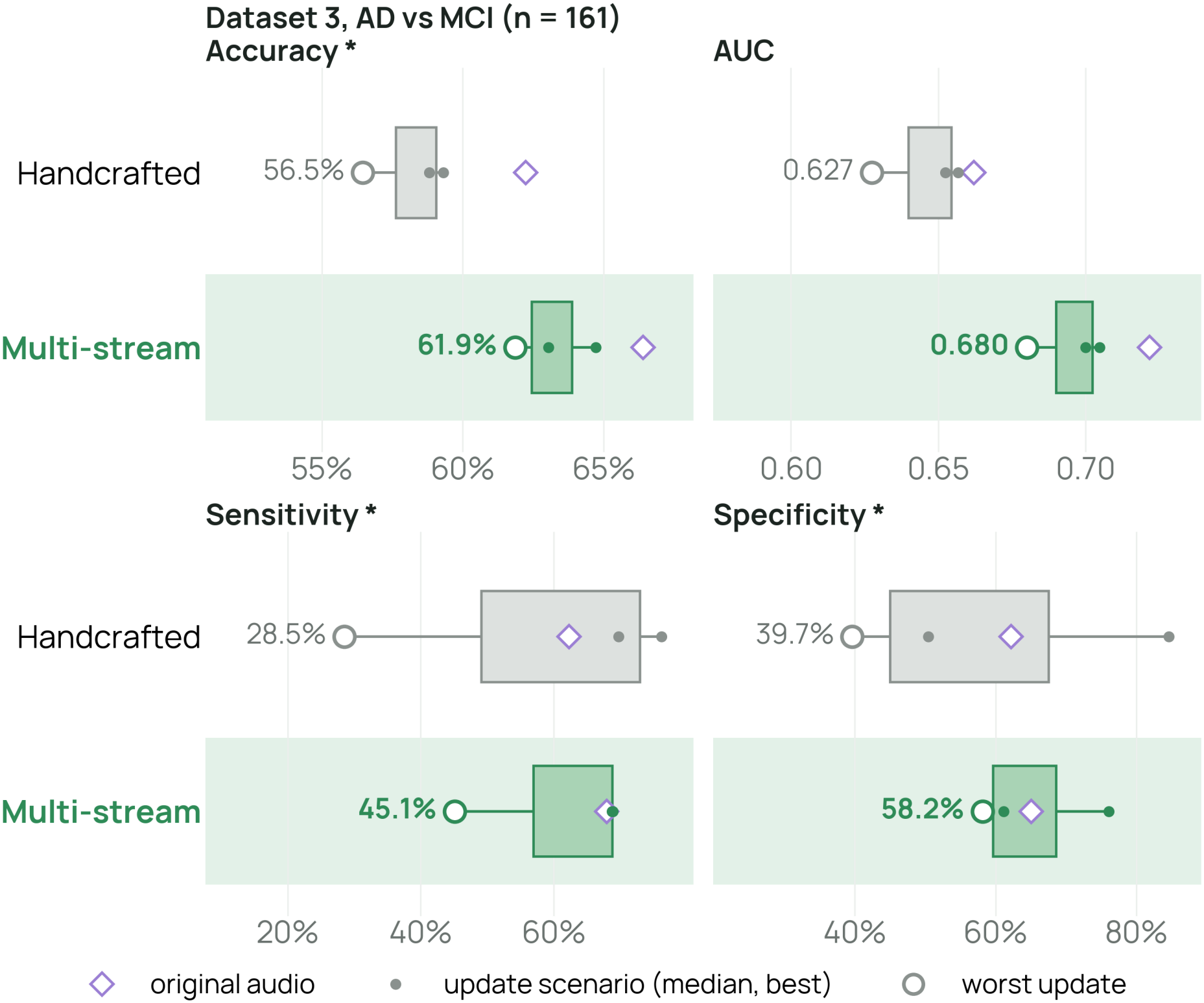
Dataset 3, AD versus MCI: accuracy, AUC, sensitivity and specificity on original audio and after simulated updates. Box and line: the three post-update scenarios; dots: median and best scenario; open circle ("worst update"): lowest value over the three update scenarios (each measure separately); diamond: original audio. No recalibration; audio mono, 16 kHz. Settings tuned within training folds (Section 2.6); fixed-settings values in Supplementary Table S5. * paired 95% CI excludes 0.

Worst-case accuracy was 71.2% vs 67.5% in Dataset 1 (+3.7 percentage points, 95% CI 0.6 to 8.5) and 66.7% vs 61.9% in Dataset 2 (+4.8, -1.9 to 11.5). Worst-case AUC was 0.792 vs 0.747 in Dataset 1 (+0.045, 0.015 to 0.085) and 0.714 vs 0.677 in Dataset 2 (+0.037, -0.036 to 0.099). Worst-case sensitivity and specificity were 58.6% vs 57.9% and 69.1% vs 69.9% in Dataset 1, and 59.5% vs 53.4% and 72.7% vs 68.2% in Dataset 2; these paired differences had confidence intervals that included 0 (Table 2).

### 3.4 Reproducibility across processing versions

Across v1, v2 and v3, the ICC(A,1) of the same person’s predicted probability was 0.858 with Multistream and 0.672 with handcrafted features in Dataset 2 (difference +0.186, 95% CI 0.122 to 0.242) and 0.657 and 0.437 in Dataset 3 (+0.220, 0.178 to 0.266) (Figure 3; Table 3). In Dataset 1 the two were similar (0.792 vs 0.777; +0.015, -0.017 to 0.045). With the fixed settings in Dataset 3, ICC(A,1) was 0.669 vs 0.444 (+0.225, 0.170 to 0.286; Supplementary Table S5).

**Figure 3.**
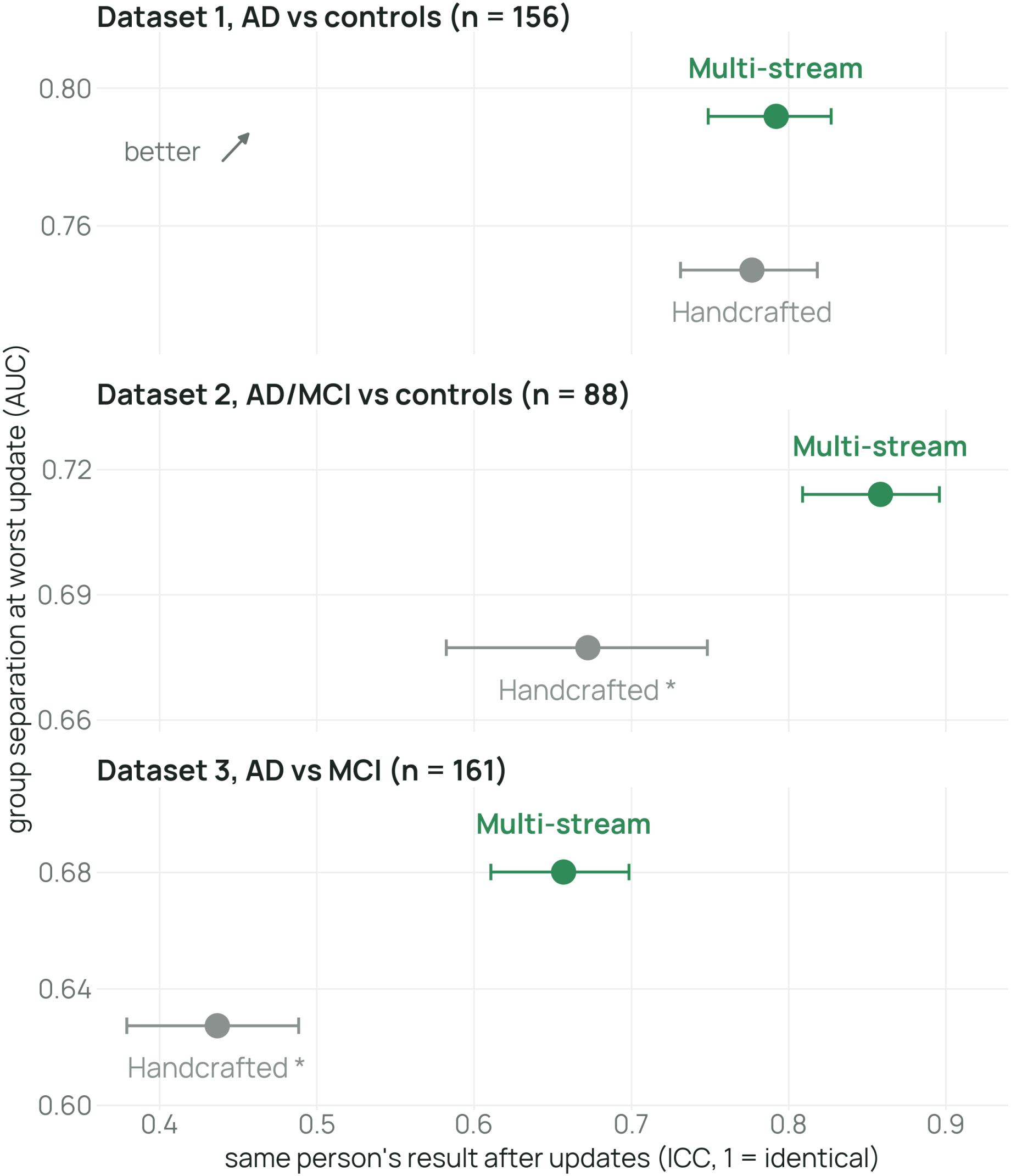
Reproducibility and worst-case discrimination in the three datasets. x axis ("same person’s result after updates"): ICC(A,1) of each model’s predicted probability for the same person across v1, v2 and v3 (model trained on v1), with 95% CI; y axis ("group separation at worst update"): worst-case AUC over the three update scenarios. * paired 95% CI of the ICC difference excludes 0. Y scales differ between panels. Panels from top to bottom: Datasets 1, 2 and 3. Dataset 3: settings tuned within training folds (Section 2.6); fixed-settings values in Supplementary Table S5.

### 3.5 False trends in simulated 52-week trials and recalibration

#### No true change (Scenario 1)

One update added a false trend to the timing features of 0.067 to 0.118 SDD per year on average, depending on dataset and update (Table 4). Without recalibration, 52.9% to 61.2% of feature-trial tests reported a significant trend (p < 0.05) where none existed. Recalibration removed 94.9% to 97.0% of the false trend and brought significant tests to 1.4% to 2.4% (nominal 5%).

#### Known decline (Scenario 2)

With a true decline of -0.28 SDD per year, the update shifted the mean estimated decline to -0.312 to -0.321 SDD per year. Because features moved in both directions, the signed mean understates the distortion: the mean absolute per-feature deviation was 21% to 42% of the true decline, depending on dataset and update (Supplementary Table S2). In Dataset 1 after v3 (Figure 4), individual features declined between 61% and 139% of the true decline (39% slower to 39% faster); after v2 the range was 56% to 144%. In Dataset 2, per-feature values ranged from 42% to 158% (v3) and 12% to 164% (v2) of the true decline (Supplementary Table S2). Recalibration removed 95.3% to 97.3% of the artificial change, the gap between the estimated and the true trend (Table 4), brought the mean estimated decline to -0.283 to -0.286 SDD per year against a true value of -0.283 to -0.284, and moved 16 or 17 of the 17 features closer to the true value. After recalibration, per-feature measured decline was between 97% and 105% of the true decline in every cell. The features that did not move closer were already within 0.01 SDD per year of the true value. The share of feature-trial tests detecting the true decline was 87.4% to 99.4% before and 98.7% to 99.7% after recalibration. Without an update, the estimated trend was -0.284 (95% CI -0.287 to -0.281) in Dataset 1 and -0.283 (-0.288 to -0.278) in Dataset 2, before and after recalibration (Table 4).

**Figure 4.**
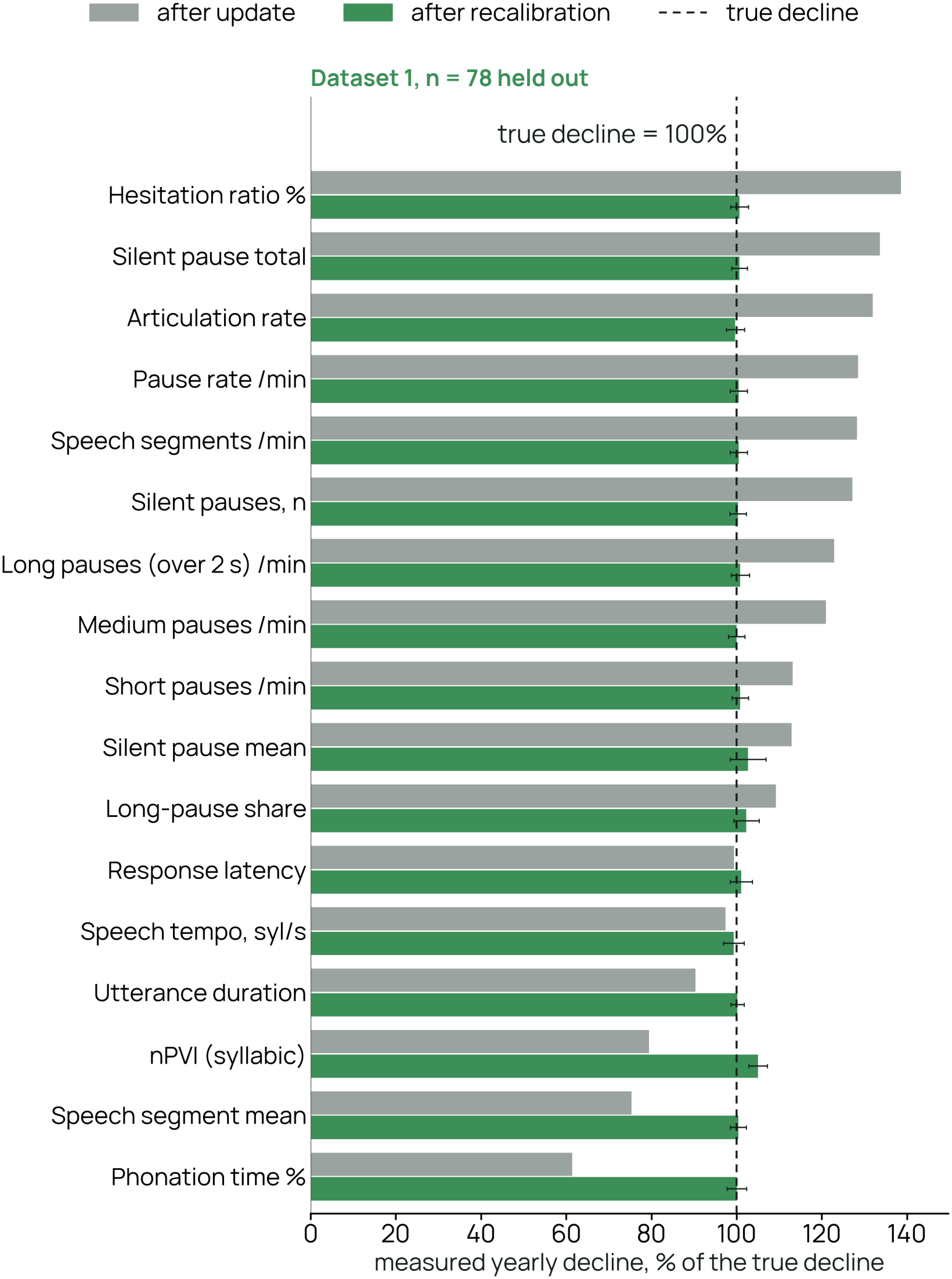
Yearly decline of each timing feature as a percentage of the true decline, Dataset 1 (78 held-out speakers), update v3. Grey: after the update, between 61% and 139% of the true decline; green: after recalibration, close to 100%. Whiskers: 95% CI over 100 simulated trials, shown on the recalibrated bars.

## 4. Discussion

### 4.1 Principal findings

Changing only the audio processing of the same recordings changed the predicted group for 18% to 32% of people (the worse of the two updates), depending on dataset and model, and added a false trend to speech timing features large enough that individual features’ measured decline ranged from 12% to 164% of the true decline across datasets and updates (39% slower to 39% faster in Dataset 1 after v3). In a trial, a change of this size could be read as cognitive decline or improvement and could hide or mimic a treatment effect.

Across processing versions, the per-person ICC of the Multi-stream model was 0.858 in Dataset 2 (the development set) and 0.657 in Dataset 3, against 0.672 and 0.437 for a model built on handcrafted speech features (paired CIs exclude 0); in Dataset 1 it was 0.792 (handcrafted 0.777), with worst-case accuracy 71.2% and AUC 0.792 (handcrafted 67.5% and 0.747; paired CIs exclude 0). In the hardest comparison, AD versus MCI, an update changed the predicted group for 27.1% (v2) and 21.0% (v3) of people with Multi-stream and 32.2% and 32.4% with handcrafted features (paired CIs exclude 0 at v2 and v3 with tuned settings, and at v3 with the fixed settings); worst-case sensitivity and specificity were 45.1% and 58.2% with Multi-stream and 28.5% and 39.7% with handcrafted features (differences +17 and +19 percentage points with tuned settings, +10 and +21 with the fixed settings, Supplementary Table S5); and per-person ICC was 0.657 with tuned and 0.669 with fixed settings (handcrafted 0.437 and 0.444). Cephalgo’s recalibration removed 95% to 97% of the false trend in simulated 52-week trials while leaving the true decline in place.

### 4.2 Stability of the Multi-stream model

The Multi-stream model was built to stay stable across recording conditions. We reported the same pattern in Parkinson’s disease speech [7, 17]. The present results extend it to AD and MCI in Slovak picture description (ICC 0.858) and Spanish read speech (ICC 0.657); in English picture description, per-person ICC was 0.792 with Multi-stream and 0.777 with handcrafted features, and worst-case accuracy and AUC were 71.2% and 0.792 with Multi-stream.

Stability of a classifier and stability of a trend are different properties. A model can keep its group-level accuracy while individual readings move, and in a longitudinal analysis every individual step is added to the trend. For this reason we evaluated both the share of changed predictions and the effect of an update on simulated trajectories.

### 4.3 Relation to previous work

Earlier studies compared recording devices, microphones, rooms and file compression at one point in time [10–13]. They show that measured values differ between recording chains, which matters when devices differ between participants or sites. The present study addresses a change within the same participant during follow-up, which can arise whether devices are provided by the sponsor or brought by participants [16]. Our results agree with the finding that speech enhancement changes AD detection behaviour [14] and with evidence from wearables that software versions can shift measured outcomes [15].

### 4.4 Implications for trials

The FDA guidance on digital health technologies expects sponsors to record updates, to check that measurements remain fit for purpose after them and to specify before unblinding how differences will be handled [16]. Our results give these steps practical content for speech:

1. Record the device model and software version with each recording.
2. Establish how each speech measure behaves when audio processing changes, before the trial.
3. Test measures on the same audio processed in different ways, which isolates the processing step.
4. Before unblinding, state in the statistical analysis plan how readings from before and after a processing change will be compared.

## 5. Limitations

The processing changes were simulated with classical noise-reduction methods applied to the same audio after added noise. This design holds the speaker and the recording fixed and changes only the processing, which is the comparison an update creates; paired recordings across real software versions are the subject of separate work. The Dataset 1 audio was released after noise reduction by the dataset providers, so its original condition is already processed. In Dataset 2 the AD or MCI group included three people with MCI, and controls were matched from a larger pool without uniform criteria screening. Dataset 3 had no clinical metadata beyond group, age and sex from file names, and its groups differed in the share of stereo files, which were downmixed to mono. Each speaker contributed one recording, so each simulated trial used two halves of one recording as sessions. Session-to-session variation therefore came only from which half was drawn, and pre-update and post-update sessions of a participant shared the same audio. The trial simulation used 17 timing features and a two-stage trend estimator; in a check on three trials per dataset and update, it correlated with a linear mixed model at r = 0.982, and the residual false trend after recalibration was 0.016 and 0.013 SDD per year with the two estimators. Dataset 3 used settings tuned within training folds, applied equally to both models, while Datasets 1 and 2 used fixed settings; with the fixed settings in Dataset 3, the original-audio AUC difference was +0.011 (-0.053 to 0.067) and the v2 changed-classification difference -4.0 points (-8.0 to 0.2), both with CIs that included 0, while the worst-case accuracy, sensitivity and specificity, ICC and v3 changed-classification differences excluded 0 (Supplementary Table S5). Sample sizes were 88 to 161 speakers per dataset, fixed by the datasets and not calculated in advance, and subgroup results by sex or age were not computed (Section 2.8).

## 6. Conclusions

A simulated change in audio processing, standing in for phone, tablet, computer and browser updates, changed the predicted group for 18% to 32% of people whose condition had not changed (the worse of two simulated updates, by dataset and model) and created false trends in speech timing features. Across audio processing versions, the per-person ICC of the Multi-stream model was 0.858 in Dataset 2 (development) and 0.657 in Dataset 3 (handcrafted features 0.672 and 0.437) and 0.792 in Dataset 1 (handcrafted 0.777), where its worst-case accuracy was 71.2% and AUC 0.792 (handcrafted 67.5% and 0.747); Cephalgo’s recalibration removed 95% to 97% of the false trend in simulated 52-week trials. Speech measures for longitudinal trials should be shown to be reliable across processing versions, and every recording should carry its device model and software version.

## Declarations

### Author contributions

AO: methodology, software, formal analysis, data curation, investigation, writing (review and editing). AI: software, data curation, writing (review and editing). LC: conceptualisation, methodology, supervision, project administration, funding acquisition, writing (original draft; review and editing). All authors approved the final version.

### Ethics statement

This study is a secondary analysis of previously collected, de-identified speech recordings from published research datasets, used under each provider’s data-use terms. No new data were collected and no participant was contacted. Ethics approval and consent for the original data collection are described in the dataset publications [19–22]. For Dataset 2, the ethics committee of the Bratislava self-governing region approved the study and the sharing of data for scientific and commercial research and for third parties, within the written informed consent [21]. For Dataset 3, participants gave written informed consent under a protocol approved by the Bioethics Committee of the University of Salamanca [22]. Dataset 1 comes from the Pitt study described by Becker et al. [20] and was obtained, like Dataset 3, through DementiaBank membership, which provides de-identified data for research under the TalkBank ground rules [31, 32].

### Patient and public involvement

No patients or members of the public took part in the design, analysis or reporting of this study, which used existing datasets.

### Data availability

The three datasets are available from their providers under their own terms: Dataset 1, the ADReSS challenge dataset [19] derived from the DementiaBank Pitt corpus [20]; Dataset 2, EWA-DB [21]; Dataset 3, the Spanish reading corpus described by Ivanova et al. [22]. Dataset 1 is distributed through DementiaBank (TalkBank) to members of the DementiaBank consortium; the Pitt corpus is cited as doi:10.21415/CQCW-1F92 [20, 31]. EWA-DB is available from its providers under an end-user licence agreement [21]. Dataset 3 is the DementiaBank Spanish Ivanova corpus, doi:10.21415/1RQE-0T23, distributed through DementiaBank under the same membership terms [22, 32]. Aggregated derived results (per-feature simulation results and the tables behind Supplementary Tables S2 and S3) are available from the corresponding author on request, subject to the dataset providers’ terms.

### Code and model availability

The Cephalgo Multi-stream model and recalibration module are proprietary and not published; they can be evaluated on a requester’s data through Cephalgo SAS (contact the corresponding author). The simulation and evaluation code is available from the corresponding author on request.

## Supporting information

Supplementary File S4 TRIPOD-AI checklist

## Data Availability

The three datasets are available from their providers under their own terms: Dataset 1, the ADReSS challenge dataset derived from the DementiaBank Pitt corpus; Dataset 2, EWA-DB; Dataset 3, the Spanish reading corpus described by Ivanova et al. Dataset 1 is distributed through DementiaBank (TalkBank) to members of the DementiaBank consortium; the Pitt corpus is cited as doi:10.21415/CQCW-1F92. EWA-DB is available from its providers under an end-user licence agreement. Dataset 3 is the DementiaBank Spanish Ivanova corpus, doi:10.21415/1RQE-0T23, distributed through DementiaBank under the same membership terms. Aggregated derived results (per-feature simulation results and the tables behind Supplementary Tables S2 and S3) are available from the corresponding author on request, subject to the dataset providers' terms. The simulation and evaluation code is available from the corresponding author on request.

## Acknowledgements

Funded by the European Union. This work was supported by the European Innovation Council (EIC) Accelerator project ADAPTE (Grant Agreement No. 190129251) and by Horizon Europe (Grant Agreement No. 101095436). Views and opinions expressed are those of the authors only and do not necessarily reflect those of the European Union, the European Innovation Council and SMEs Executive Agency (EISMEA) or the European Health and Digital Executive Agency (HaDEA). Neither the European Union nor the granting authorities can be held responsible for them. The authors thank the teams behind the Dataset 1 [19], Dataset 2 [21] and Dataset 3 [22] corpora. Use of the Pitt corpus is supported by NIA grants AG03705 and AG05133 [20, 31]. Use of EWA-DB is acknowledged by citing Rusko et al. [21], and use of the Dataset 3 corpus by citing Ivanova et al. [22], as the providers require.

## Use of AI tools

The authors used AI assistants (Claude, Anthropic) to help write analysis code, check references and draft and edit the manuscript. The authors designed the study, checked all analyses and reported numbers against the result files, and take full responsibility for the content.

---

**Supplementary Table S1.** Per-scenario performance. Scenario A: trained on v1, tested on v2; B: v1 to v3; C: v1 and v2 to v3.

| **Dataset** | **Model** | **Scenario** | **Accuracy, %** | **AUC** | **Sensitivity, %** | **Specificity, %** |
|---|---|---|---|---|---|---|
| 1 | Multi-stream | Original audio | 74.4 | 0.840 | 75.6 | 73.1 |
| 1 | Multi-stream | A | 71.4 | 0.801 | 73.7 | 69.1 |
| 1 | Multi-stream | B | 71.2 | 0.796 | 58.6 | 83.7 |
| 1 | Multi-stream | C | 71.5 | 0.792 | 64.6 | 78.5 |
| 1 | Handcrafted | Original audio | 72.1 | 0.805 | 73.7 | 70.5 |
| 1 | Handcrafted | A | 72.1 | 0.782 | 74.2 | 69.9 |
| 1 | Handcrafted | B | 68.0 | 0.765 | 57.9 | 78.1 |
| 1 | Handcrafted | C | 67.5 | 0.747 | 63.2 | 71.8 |
| 2 | Multi-stream | Original audio | 78.3 | 0.814 | 77.7 | 78.9 |
| 2 | Multi-stream | A | 71.5 | 0.772 | 65.0 | 78.0 |
| 2 | Multi-stream | B | 66.7 | 0.714 | 59.5 | 73.9 |
| 2 | Multi-stream | C | 68.9 | 0.723 | 65.0 | 72.7 |
| 2 | Handcrafted | Original audio | 71.3 | 0.783 | 71.8 | 70.7 |
| 2 | Handcrafted | A | 67.5 | 0.744 | 55.2 | 79.8 |
| 2 | Handcrafted | B | 61.9 | 0.677 | 53.4 | 70.5 |
| 2 | Handcrafted | C | 63.9 | 0.685 | 59.5 | 68.2 |
| 3 | Multi-stream | Original audio | 66.4 | 0.722 | 68.0 | 65.1 |
| 3 | Multi-stream | A | 61.9 | 0.680 | 45.1 | 76.1 |
| 3 | Multi-stream | B | 63.0 | 0.700 | 68.8 | 58.2 |
| 3 | Multi-stream | C | 64.7 | 0.705 | 68.9 | 61.1 |
| 3 | Handcrafted | Original audio | 62.2 | 0.662 | 62.3 | 62.2 |
| 3 | Handcrafted | A | 58.8 | 0.652 | 28.5 | 84.6 |
| 3 | Handcrafted | B | 56.5 | 0.627 | 76.2 | 39.7 |
| 3 | Handcrafted | C | 59.3 | 0.657 | 69.7 | 50.5 |

**Supplementary Table S2.** Per-feature measured yearly decline as a percentage of the true decline (Scenario 2), before / after recalibration. Each value is the mean estimated trend divided by the true trend, × 100, computed from the per-feature simulation results (100 trials per cell).

| **Feature** | **Dataset 1, v2** | **Dataset 1, v3** | **Dataset 2, v2** | **Dataset 2, v3** |
|---|---|---|---|---|
| Speech tempo (syllables/s) | 104 / 99 | 97 / 99 | 74 / 98 | 73 / 98 |
| Articulation rate | 141 / 100 | 132 / 100 | 145 / 100 | 139 / 100 |
| Phonation time, % | 56 / 100 | 61 / 100 | 36 / 99 | 42 / 99 |
| Silent pauses, n | 133 / 100 | 127 / 100 | 162 / 102 | 148 / 101 |
| Silent pause total, s | 137 / 101 | 134 / 101 | 155 / 101 | 149 / 101 |
| Silent pause mean, s | 109 / 103 | 113 / 103 | 111 / 100 | 128 / 104 |
| Hesitation ratio, % | 144 / 101 | 139 / 101 | 164 / 101 | 158 / 101 |
| Pause rate, per min | 136 / 101 | 129 / 100 | 163 / 102 | 151 / 102 |
| Short pauses (0.3 to 0.5 s), per min | 117 / 101 | 113 / 101 | 125 / 101 | 110 / 101 |
| Medium pauses (0.5 to 2 s), per min | 128 / 100 | 121 / 100 | 149 / 101 | 145 / 101 |
| Long pauses (over 2 s), per min | 123 / 101 | 123 / 101 | 128 / 101 | 123 / 101 |
| Long-pause share | 104 / 102 | 109 / 102 | 107 / 100 | 116 / 104 |
| Speech segments, per min | 135 / 101 | 128 / 100 | 163 / 102 | 151 / 102 |
| Speech segment mean, s | 69 / 100 | 75 / 100 | 12 / 99 | 45 / 99 |
| Response latency, s | 99 / 101 | 99 / 101 | 101 / 98 | 104 / 97 |
| Utterance duration, s | 88 / 100 | 90 / 100 | 65 / 99 | 63 / 99 |
| nPVI (syllabic) | 61 / 101 | 79 / 105 | 66 / 98 | 72 / 99 |

**Supplementary Table S3.** Stress test with a fourth processing version (v4). Simulated 52-week trials as in Table 4, with v4 as the update version; 17 timing features; 100 trials per cell; units: SDD per year; 95% CIs from 2,000 bootstrap resamples over trials. Per-feature values are the mean estimated trend divided by the true trend, × 100.

| **Dataset (held out)** | **Scenario 1: mean absolute false trend, before → after** | **Share re-moved (95% CI)** | **Tests with p < 0.05, be-fore → after** | **Scenario 2: mean estimated trend, before → after** | **Share of artifi-cial change re-moved (95% CI)** | **Features closer to true** | **Per-feature decline, % of true, before → after** |
|---|---|---|---|---|---|---|---|
| 1 (78) | 0.214 → 0.004 | 98.3% (95.6 to 98.5) | 72.2% → 0.9% | -0.216 → -0.285 | 97.8% (95.5 to 98.3) | 16 of 17 | -51 to 251 → 94 to 106 |
| 2 (45) | 0.048 → 0.004 | 91.6% (84.6 to 95.1) | 25.8% → 2.7% | -0.255 → -0.285 | 92.0% (85.3 to 95.2) | 16 of 17 | 59 to 136 → 98 to 103 |

True mean trend in Scenario 2: -0.284 (Dataset 1) and -0.283 (Dataset 2) SDD per year.

**Supplementary File S4.** TRIPOD+AI checklist (uploaded as a separate file).

**Supplementary Table S5.** Dataset 3 (AD versus MCI) with the fixed settings of Datasets 1 and 2. Same speakers, folds and inputs as in Table 2, with the fixed model settings and decision threshold of Datasets 1 and 2 (no tuning within training folds). Means over 10 repeats of 5-fold cross-validation. Scenarios as in Supplementary Table S1; worst case is the lowest value of each measure over scenarios A, B and C. 95% CIs in brackets from 1,000 speaker-level bootstrap resamples, as in Table 2: percentile intervals for single models (original-audio AUC, changed classification, ICC), basic intervals for paired differences (Multi-stream minus handcrafted); * CI excludes 0. AUC differences in AUC units, other differences in percentage points; differences are computed from unrounded values.

| **Dataset** | **Model** | **Scenario** | **Accuracy, %** | **AUC** | **Sensitivity, %** | **Specificity, %** |
|---|---|---|---|---|---|---|
| 1 | Multi-stream | Original audio | 74.4 | 0.840 | 75.6 | 73.1 |
| 1 | Multi-stream | A | 71.4 | 0.801 | 73.7 | 69.1 |
| 1 | Multi-stream | B | 71.2 | 0.796 | 58.6 | 83.7 |
| 1 | Multi-stream | C | 71.5 | 0.792 | 64.6 | 78.5 |
| 1 | Handcrafted | Original audio | 72.1 | 0.805 | 73.7 | 70.5 |
| 1 | Handcrafted | A | 72.1 | 0.782 | 74.2 | 69.9 |
| 1 | Handcrafted | B | 68.0 | 0.765 | 57.9 | 78.1 |
| 1 | Handcrafted | C | 67.5 | 0.747 | 63.2 | 71.8 |
| 2 | Multi-stream | Original audio | 78.3 | 0.814 | 77.7 | 78.9 |
| 2 | Multi-stream | A | 71.5 | 0.772 | 65.0 | 78.0 |
| 2 | Multi-stream | B | 66.7 | 0.714 | 59.5 | 73.9 |
| 2 | Multi-stream | C | 68.9 | 0.723 | 65.0 | 72.7 |
| 2 | Handcrafted | Original audio | 71.3 | 0.783 | 71.8 | 70.7 |
| 2 | Handcrafted | A | 67.5 | 0.744 | 55.2 | 79.8 |
| 2 | Handcrafted | B | 61.9 | 0.677 | 53.4 | 70.5 |
| 2 | Handcrafted | C | 63.9 | 0.685 | 59.5 | 68.2 |
| 3 | Multi-stream | Original audio | 66.4 | 0.722 | 68.0 | 65.1 |
| 3 | Multi-stream | A | 61.9 | 0.680 | 45.1 | 76.1 |
| 3 | Multi-stream | B | 63.0 | 0.700 | 68.8 | 58.2 |
| 3 | Multi-stream | C | 64.7 | 0.705 | 68.9 | 61.1 |
| 3 | Handcrafted | Original audio | 62.2 | 0.662 | 62.3 | 62.2 |
| 3 | Handcrafted | A | 58.8 | 0.652 | 28.5 | 84.6 |
| 3 | Handcrafted | B | 56.5 | 0.627 | 76.2 | 39.7 |
| 3 | Handcrafted | C | 59.3 | 0.657 | 69.7 | 50.5 |

