## Supplementary File S4 TRIPOD-AI checklist for "Simulated software updates that change audio processing can mimic cognitive change in speech-based measures for Alzheimer’s disease trials: stability and recalibration across three speech datasets"

Simulated software updates that change audio processing can mimic cognitive change in speech-based measures for Alzheimer's disease trials: stability and recalibration across three speech datasets.

Checklist: Collins GS et al. TRIPOD+AI statement. BMJ 2024;385:e078378. D = development, E = evaluation. Status: R = reported, NA = not applicable.

| Item | Checklist item (short) | Status | Where reported |
| --- | --- | --- | --- |
| 1 | Title: development or evaluation, population, outcome | R | Title; Section 2.1 |
| 2 | Abstract | R | Abstract; data source dates and settings in Section 2.2; intended use in Introduction; models in Section 2.5 |
| 3a | Healthcare context, rationale, existing models | R | Introduction |
| 3b | Target population, intended purpose, users | R | Introduction, last paragraph |
| 3c | Known health inequalities | R | Introduction, last paragraph; Section 5 |
| 4 | Objectives | R | Introduction (three questions); Section 2.1 (development and evaluation datasets) |
| 5a | Data sources | R | Section 2.2; Table 1; Section 5 |
| 5b | Dates of data collection | R | Section 2.2 |
| 6a | Setting and centres | R | Section 2.2 |
| 6b | Eligibility criteria | R | Section 2.2; Table 1 |
| 6c | Treatments received | NA | Diagnostic classification from speech; no treatment is modelled |
| 7 | Data preprocessing and quality checks | R | Sections 2.2, 2.3 and 2.4 |
| 8a | Outcome and how assessed | R | Section 2.7 |
| 8b | Qualifications of outcome assessors | R | Section 2.7 |
| 8c | Blinding of outcome assessment | R | Section 2.7 |
| 9a | Choice of predictors | R | Section 2.5 (comparator: XGBoost classifier on standard handcrafted speech features; Multi-stream inputs proprietary; not disclosed) |
| 9b | Definition and measurement of predictors | R | Sections 2.2, 2.4 and 2.5; Multi-stream inputs proprietary; not disclosed |
| 9c | Qualifications of predictor assessors | NA | All predictors computed automatically from the recordings; no human rater |
| 10 | Sample size | R | Section 2.6; Section 5 |
| 11 | Missing data | R | Sections 2.2 and 2.4 |
| 12a | Data use (development and evaluation split) | R | Sections 2.6 and 2.9 |
| 12b | Predictor handling | R | Section 2.4 (every processed version analysed; no recording rejected); predictor handling proprietary; not disclosed |
| 12c | Model type, building, tuning, internal validation | R | Sections 2.1, 2.5 and 2.6 (internal validation reported; composition, settings and tuning proprietary; not disclosed) |
| 12d | Heterogeneity across clusters | R | Datasets analysed separately; results per dataset (Tables 2 and 3) |
| 12e | Performance measures | R | Sections 2.7 and 2.8 |
| 12f | Model updating | R | Recalibration results in Section 3.5, Table 4 and Supplementary Table S3; module proprietary; not disclosed |
| 12g | Evaluation of model output | R | Sections 2.6 and 2.7 |
| 13 | Class imbalance | R | Table 1 (group sizes); Section 2.6 (both models evaluated the same way); handling proprietary; not disclosed |
| 14 | Fairness | R | Section 2.8; Section 5 |
| 15 | Model output and decision threshold | R | Sections 2.5 and 2.6 (one prediction per recording; fixed and tuned settings reported); threshold choice proprietary; not disclosed |
| 16 | Differences between development and evaluation data | R | Section 2.1; Table 1 |
| 17 | Ethics approval and consent | R | Declarations, Ethics statement |
| 18a | Funding | R | Declarations, Funding and Acknowledgements |
| 18b | Conflicts of interest | R | Declarations, Competing interests |
| 18c | Protocol | R | Section 2.1 |
| 18d | Registration | R | Section 2.1 |
| 18e | Data sharing | R | Declarations, Data availability |
| 18f | Code sharing | R | Declarations, Code and model availability (code available from the corresponding author on request) |
| 19 | Patient and public involvement | R | Declarations, Patient and public involvement |
| 20a | Participant flow | R | Section 2.2; Table 1 |

| Item | Checklist item (short) | Status | Where reported |
| --- | --- | --- | --- |
| 20b | Participant characteristics | R | Section 3.1; Table 1 |
| 20c | Comparison of development and evaluation data | R | Section 3.1 |
| 21 | Number of participants and outcome events | R | Sections 2.9 and 3.1; Table 1 |
| 22 | Full model and access | R | Declarations, Code and model availability (proprietary and not published; can be evaluated on a requester's data through Cephalgo SAS) |
| 23a | Performance with confidence intervals, including subgroups | R | Sections 3.2 to 3.4; Tables 2 and 3; Section 5 |
| 23b | Heterogeneity across clusters | R | Sections 3.2 to 3.4, per dataset |
| 24 | Model updating results | R | Section 3.5; Table 4 |
| 25 | Interpretation | R | Section 4 |
| 26 | Limitations | R | Section 5 |
| 27a | Handling of poor-quality or unavailable input | R | Section 2.4 |
| 27b | User interaction and expertise | R | Introduction, last paragraph |
| 27c | Future research | R | Section 5 |
